# Prenatal Exposure to Benzene, Toluene, Ethylbenzene, and Xylene and Respiratory Infections During the First Two Years of Life: Findings from a US Birth Cohort

**DOI:** 10.64898/2026.12.03.26368040

**Authors:** Homegnon A. F. Bah, Brendan F. O’Leary, Alexandra R. Sitarik, Emily Leydet, Yaoxian Huang, Christine Cole Johnson, Gil Mor, Jiahui Ding, Jennifer K. Straughen, Andrea E. Cassidy-Bushrow

## Abstract

**Background:** Prenatal exposure to benzene, toluene, ethylbenzene, and xylene (BTEX) is associated with altered lung and immunologic function in children, but evidence for associations with early-life respiratory infection is limited.

**Methods:** We studied 692 maternal-child pairs from the Wayne County Health Environment Allergy and Asthma Longitudinal (WHEALS) Study, a birth cohort in metropolitan Detroit (recruited August 2003 through November 2007). Prenatal residential addresses were geocoded and linked to spatiotemporal models developed to estimate average BTEX exposure. Parents reported children’s respiratory infection during follow-up visits at 1, 6, 12, and 24 months of age. Cox proportional hazards regression models were fit to examine prenatal BTEX associations with respiratory infection, as well as upper and lower respiratory infection. BTEX was categorized into quartiles to examine non-linearity.

**Results:** Mean prenatal BTEX exposure was 13.6 ± 2.7 µg/m^3^. Median survival time for respiratory infection was 0.69 years. A non-linear relationship between prenatal BTEX exposure and risk of respiratory infection was observed; prenatal BTEX exposure in the second quartile was associated with lower risk (hazard ratio = 0.58, 99% CI: 0.39-0.88) of respiratory infection by age 2 years. A similar non-linear association was identified between prenatal BTEX exposure and upper respiratory infection among male children only.

**Conclusion:** The lowest quartile of prenatal BTEX exposure was associated with highest risk whereas the second quartile was associated with lowest risk of respiratory infection in early life. Studies incorporating indoor BTEX exposure and detailed infection information are needed to further elucidate this relationship.

**KEY MESSAGES:** *What is already known on this topic:* Most research has focused on BTEX exposure postnatally, but little is known about prenatal BTEX exposure and respiratory infection during early life.

*What this study adds:* Our findings suggest a non-linear association between prenatal BTEX exposure and the risk of respiratory infection in early life, with possible sex-specific differences.

*How this study might affect research, practice or policy:* Future research should be conducted to further examine this complex relationship and underlying mechanisms, which could inform environmental policies and improve children’s respiratory health.

## INTRODUCTION

Pediatric respiratory infection is a leading cause of morbidity and mortality worldwide.^1,2^ In the United States (US), the prevalence of respiratory infections is similar to that from other countries,^3^ but mortality has declined.^4–6^ However, pediatric respiratory infections remain a major cause of hospitalization, impose a considerable burden on health care systems,^1,2,4^ and negatively impact both child and family quality of life.^7^

The pathophysiology of respiratory infections involves multiple factors, including the specific infectious agent, the nasal microbiome, nutritional status, age, genetic susceptibility, host immunity, and environmental exposures. ^1^ Air pollution may contribute to the occurrence and severity of respiratory infections in children.^1,8^ Most studies have focused on particulate matter, nitrogen oxides and ozone.^8–16^ Much less, however, is known about the role of volatile organic compounds (VOCs) in respiratory infection risk,^17^ in particular, benzene, toluene, ethylbenzene, and xylene (BTEX), a mixture of aromatic VOCs^18^ widely present in urban environments. BTEX arises due to traffic emissions, fuel evaporation, and industrial activities and are among the most abundantly produced and environmentally persistent pollutants worldwide.^19–22^

Research on the respiratory effects of VOCs has primarily focused on exposures occurring postnatally, particularly in children and adolescents.^23–25^ Little is known about prenatal exposure to these pollutants and their associations with respiratory health in early life. Moreover, most previous studies focused on non-infectious respiratory outcomes, including lung function, asthma symptoms, and wheezing.^17,26–28^ Although vulnerability to pollutants and respiratory infections is often highest during early life,^8,29^ to our knowledge the only study that has investigated the association between prenatal ambient BTEX (specifically benzene) exposure and risk of respiratory infections in very young children was conducted in Spain.^16,30^ The authors reported higher benzene ambient exposure associated with increased risk of lower respiratory infection (LRI) up to 18 months of age.^30^ Prenatal exposure to pollutants such as BTEX components may alter biological pathways involved in airway development and cell maturation, as well as immune function, potentially increasing susceptibility to respiratory infections in childhood.^29^ Indeed, studies have reported the association between prenatal exposure to BTEX or benzene and altered maternal^31,32^ and child^33^ inflammatory and immunological measures. Recent mouse studies suggest prenatal benzene exposure disrupts offspring immune development through placental and maternal immune activation and may increase susceptibility to postnatal pulmonary infection and inflammatory injury in a sex-specific manner.^34,35^ Interestingly, susceptibility to prenatal air pollution appears to be sexually dimorphic, with human female infant lung function reported to be more vulnerable to prenatal household air pollution exposure.^36^ Previous studies have reported the “male disadvantage” theory, which posits that male lungs at early life stages mature more slowly than female lungs^37^ and that male fetuses may be more susceptible to a variety of environmental toxicants.^38,39^ These findings underscore the need to examine sex-specific sensitivity to VOCs.

A better understanding of the role of prenatal exposure to BTEX on risk of respiratory infections in young children may lead to improved prevention strategies, including mitigation of non-criteria pollutants. We hypothesized that higher prenatal exposure to BTEX would be associated with increased risk of respiratory infections in children during the first 2 years of life. We further evaluated trimester-specific BTEX exposure to explore potential critical windows of susceptibility and examined potential differences by infant sex.

## METHODS

### Study Population

Data are from the previously described Wayne County Health Environment Allergy and Asthma Longitudinal Study (WHEALS).^40^ Women ages 21-49 years, in their second trimester or later, living in urban and suburban Detroit, Michigan and who intended to remain in the area for at least 2 years were eligible. Recruitment from Henry Ford Health obstetrics clinics spanned August 2003 through November 2007; in total, 1258 maternal-child pairs were recruited.

Interviewer-administered questionnaires were conducted during the prenatal period and at 1, 6, 12, and 24 months after the child’s birth. This study was approved by the Henry Ford Health Institutional Review Board (IRB #1881-29). All participants provided written informed consent.

### Patient and Public Involvement

Patients and the public were not involved in the design, conduct of this project, reporting or dissemination plans of this research.

### BTEX Data Source and Modeling

The generation of BTEX exposure data relied on synthesizing temporal data with monthly spatial concentration distributions. Temporal BTEX exposure data were extracted from the National Air Toxics Assessment sites in Dearborn and East 7 Mile, and Southwestern Detroit, between 2003 and 2007 with sampling frequencies ranging from daily to approximately every 6-12 days, varying seasonally, and the Detroit Exposure and Aerosol Research Study (DEARS), which incorporated concurrent ambient VOC monitoring in 5 exposure monitoring zones to characterize spatial variability and microenvironmental exposure across metropolitan Detroit ^41–43^ (Table 1). National Air Toxics Assessment samples used whole-air sampling with evacuated, passivated stainless-steel canisters following US Environmental Protection Agency Compendium Method TO-15. Time-integrated air samples were analyzed by gas chromatography-mass spectrometry following cryogenic pre-concentration. DEARS used Carbopack-X passive diffusive samplers deployed at residential outdoor monitoring locations.^43^ Following collection, TO-15 canister samples were cryogenically pre-concentrated prior to gas chromatography-mass spectrometry analysis, whereas Carbopack-X passive samplers were purged with dry helium, thermally desorbed, and subsequently analyzed by gas chromatography-mass spectrometry.

**Table 1:** Summary of DEARS Emission Monitoring Areas (EMAs) and supplemental National Air Toxic Assessment (NATA) ambient monitoring locations used to characterize industrial, traffic-related, and regional volatile organic compound exposure environments across the Detroit metropolitan area between 2003 and 2007.

| Source | Name | Primary Exposure Characterization | Sampling Period |
|---|---|---|---|
| NATA | Dearborn | Urban industrial monitoring site | Every 6 days, continuous monitoring from January 2003 through December 2007 |
| NATA | East 7 Mile | Urban residential/mobile-source site | Daily monitoring during summer months (April-September) from 2003-2006 |
| NATA | Southwestern | Industrial and transportation corridor | Monitoring every 6-25 days, continuous from January 2003 through December 2007 |
| DEARS | EMA 1 | Industrial corridor | 5 consecutive 24-hour samples during repeated summer and winter campaigns (2004–2007) |
| DEARS | EMA 3 | Transportation corridor |  |
| DEARS | EMA 4 | Mixed industrial/urban |  |
| DEARS | EMA 5 | Industrial residential |  |
| DEARS | EMA 6 | Mobile-source freeway emissions |  |

DEARS, Detroit Exposure and Aerosol Research Study; EMA, Emission Monitoring Area.

Monthly BTEX exposure surfaces for 2003-2007 were generated by integrating monthly spatial concentration models from the Geospatial Determinants of Health Outcomes Consortium^44^ with temporally resolved National Air Toxics Assessment sites and DEARS monitoring data using a spatiotemporal scaling approach. Spatial structure was derived from high-resolution kriged concentration fields, which preserve neighborhood-scale variability (300 meters grid spacing), while temporal variability was incorporated using monthly averages from fixed monitoring time series. Monthly spatial models were first constructed from weighted interpolation of anchor spatial datasets and subsequently adjusted using a spatially uniform temporal scaling factor derived from differences between spatial model averages and monitoring-based monthly means.^44^ Online supplemental Figure 1 provides an overview of yearly concentration and spatial patterns in the air quality dataset; monthly BTEX concentration models were averaged by year to generate annual geospatial surfaces.^44^

### BTEX Exposure Assignment

Maternal addresses were self-reported prenatally and geocoded to the nearest grid centroid. The developed BTEX models were used to assign monthly prenatal exposure estimates to each participant using grid-level BTEX concentrations at approximately city block-scale spatial resolution. Average BTEX concentration (µg/m^3^) throughout pregnancy, as well as trimester-specific averages, were calculated using the monthly means corresponding to the period of interest. Exposure for each participant was defined using the closest centroid, with values averaged across all relevant months within each interval. Participants (n = 692; online supplemental Table 1) were included only if the nearest centroid was within 1 km of the reported prenatal address.

### Respiratory Infection Outcomes

Parents or guardians (primarily mothers) were asked to report all separate episodes of infection during follow-up visits when children were 1, 6, 12, and 24 months old. At each visit, they were asked about infections since last contact, or since birth for the 1-month visit. The child was considered to have a parental-reported respiratory infection at each visit if a diagnosis of any of the following were reported (as either “yes” or “suspect”): LRI, bronchiolitis, upper respiratory infection (URI), bronchitis, croup, respiratory syncytial virus, influenza respiratory, cold, pneumonia, and viral infection. A time to event variable was derived by combining all longitudinal responses; as the outcome of respiratory infection is interval-censored (i.e., events occur sometime between the latest negative report and the earliest positive report), the random point value imputation approach was utilized, which has been shown to produce accurate incidence estimates.^45^ Specifically, follow-up time was calculated as follows: i) when respiratory infection was reported during follow-up with a prior negative report, follow-up time was set to a randomly sampled age between the age at the last negative report and the age at the first positive report; ii) if respiratory infection was reported during follow-up, but no negative reports were provided prior to that, follow-up time was set to a randomly sampled age between 0 and the age at the first positive report; iii) if no positive report of respiratory infection was provided throughout follow-up, participants were censored at the time of the last negative report.

In addition to time to any respiratory infection, separate outcomes were also derived for LRI (combining LRI, bronchitis, respiratory syncytial virus, influenza, pneumonia, and bronchiolitis) and URI (combining URI, croup, and cold). Further, ever being hospitalized for any respiratory infection (plus having a diagnosis of the respiratory infection at the time of hospitalization) was derived as a dichotomous variable.

### Covariates

Body mass index first measured during pregnancy, firstborn status, gestational age at birth, child sex, and date of delivery (to derive year and season of birth) were abstracted from prenatal and delivery records. Maternal education, marital status, mother’s report of the child’s race, prenatal smoking status, daycare attendance, and breastfeeding status at 1 month were obtained from questionnaires administered during follow-up visits.^40,46^

### Statistical Analysis

The association between continuous BTEX and risk of respiratory infection was first examined using Cox proportional hazards models; hazard ratios (HR) and corresponding 95% CIs were calculated for every 1 standard deviation increase in BTEX exposure. Model assumptions including proportional hazards and linearity were examined for potential violations. Plots of Martingale residuals revealed the linearity assumption was violated (online supplemental Figure 2), and transformations of the continuous distribution failed to satisfy the linearity assumption. Thus, BTEX was primarily treated as categorical using quartiles (first quartile lowest and fourth quartile the highest levels), as it provided reasonable sample sizes in each category (N = 173), and explained a large proportion of the variability in the residual pattern.

BTEX quartiles during pregnancy were then evaluated for association with potential confounders using chi-square tests and analysis of variance. Associations between potential confounders and respiratory infection risk were examined using cox proportional hazards models. Models were examined both before and after adjusting for daycare attendance in first 6 months, firstborn status, season of birth (or trimester season for trimester-specific effects), year of birth, and breastfeeding status at 1 month. As not all covariates could be included due to sample size limitations, this final set of adjustment covariates was considered as potential confounders based on known association with BTEX exposure or respiratory infection^16,30,47–50^ and by evaluating exposure/confounder and confounder/outcome associations.

Adjusted survival curves were plotted using the “adjustedCurves” R package.^51^ When comparisons were made between quartiles, pairwise comparisons were calculated using the “rms” R package,^52^ after applying the Bonferroni correction (alpha = 0.05/6 ∼ 1%) and 99% CIs to accompany HR estimates. Effect modification by daycare attendance, child sex, and preterm birth was pre-specified and tested using interaction terms in Cox regression models. Logistic regression models were utilized to compare the odds of ever being hospitalized for a respiratory infection throughout follow-up by prenatal BTEX. All analyses were conducted using R version 4.4.3. Statistical significance was pre-specified at 0.05.

## RESULTS

Of the 1258 maternal-child pairs in the WHEALS birth cohort, 692 (55%) were included in analyses (online supplemental Figure 3). Mothers were on average 29.4 (± 5.4) years old at time of delivery, and 52.9% had at least some college education. Table 2 shows the distribution of participant characteristics according to BTEX exposure quartiles. Breastfeeding, season of delivery, and year of birth showed significant associations with BTEX exposure quartile (Table 2).

**Table 2:**
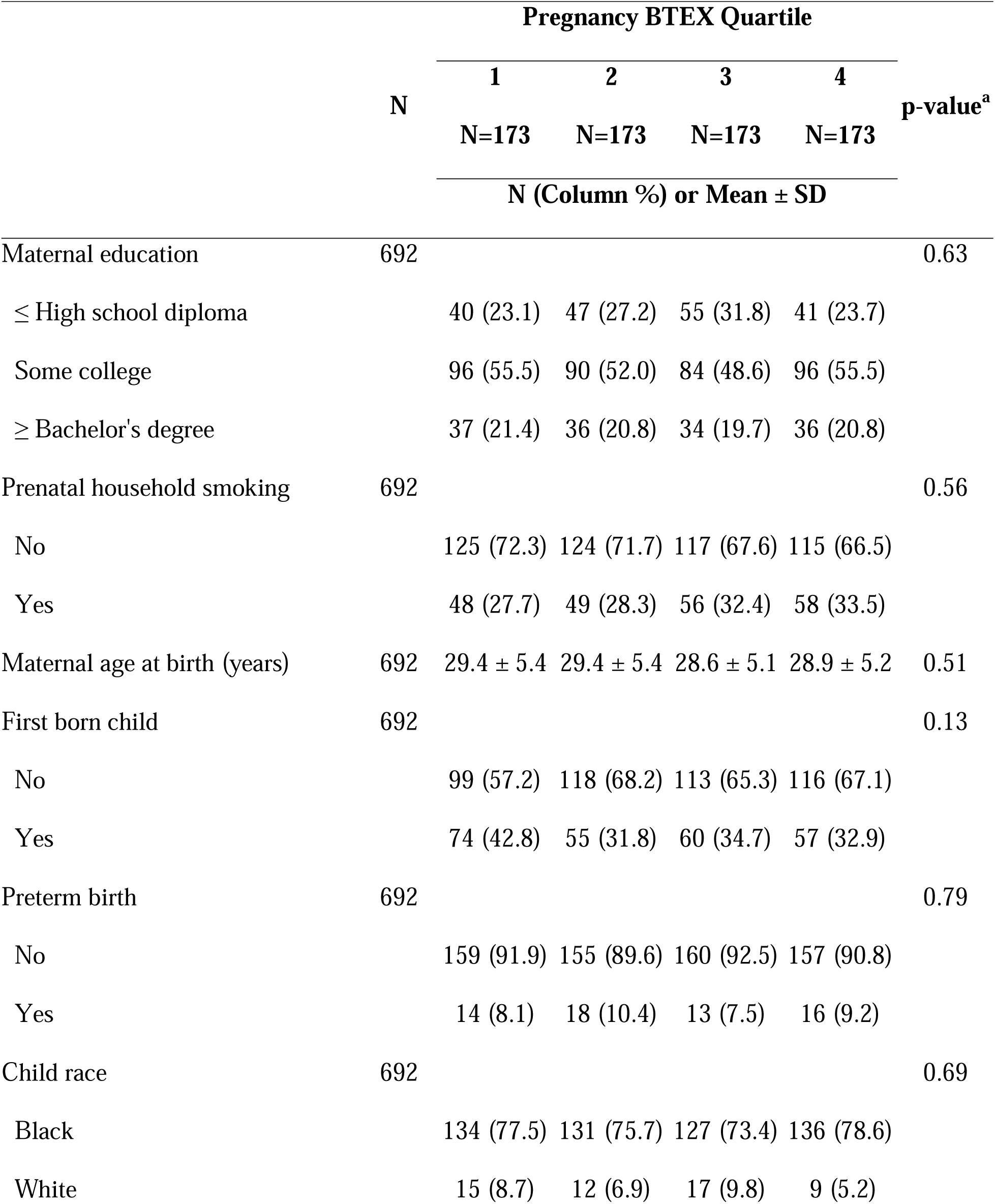
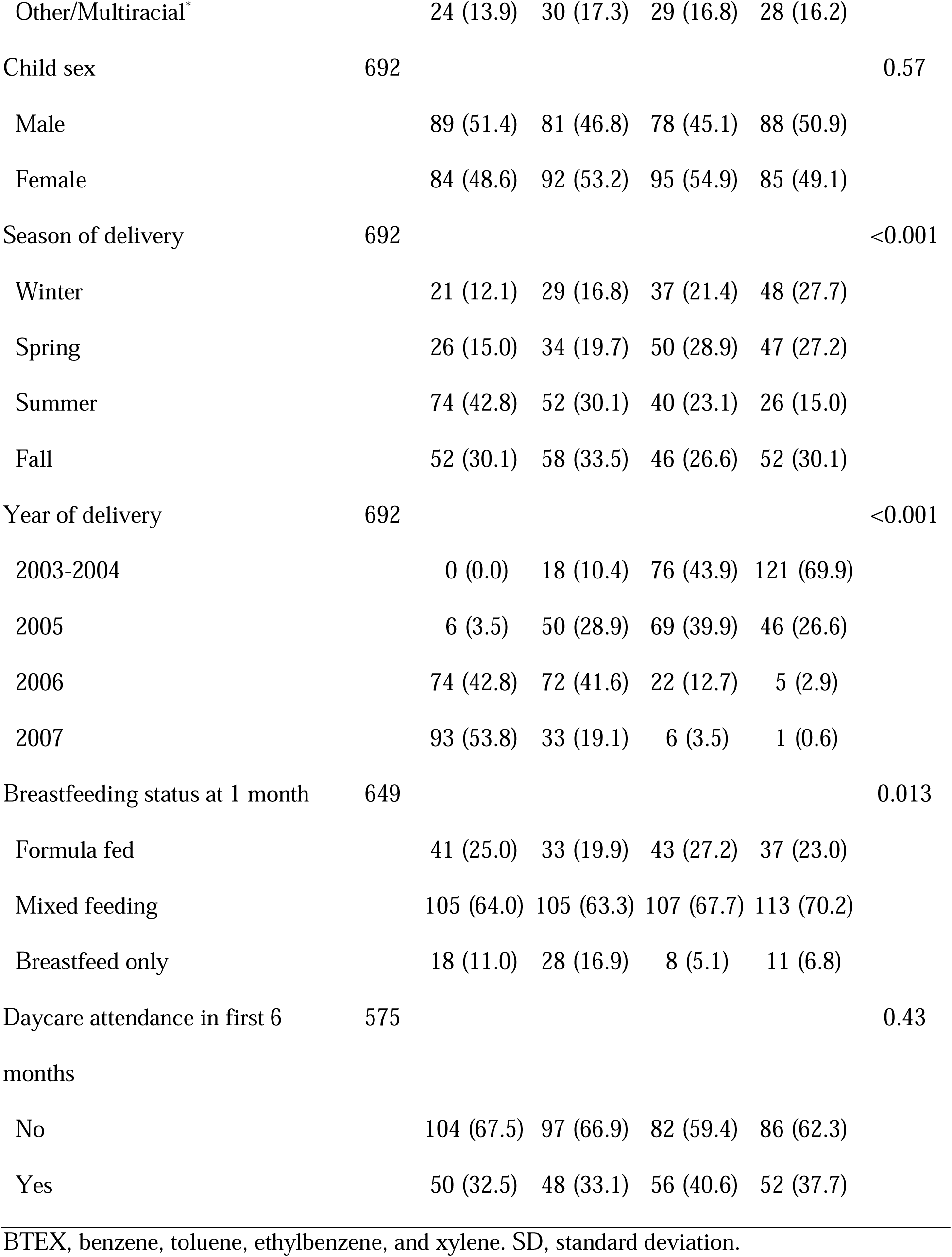
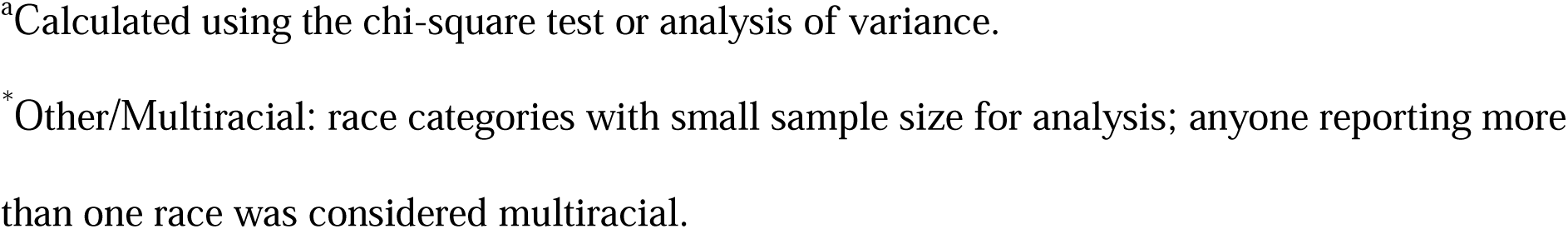
Participant demographic, prenatal and offspring characteristics according to BTEX exposure quartiles (level).

Median time to when 50% of children had a reported respiratory infection (survival time) was 0.69 years (95% CI: 0.62-0.79); 75% had a reported respiratory infection by age 2 (online supplemental Figure 4). Daycare attendance was the only covariate significantly associated with the risk of respiratory infection; children attending daycare in the first 6 months of life had higher risk (HR = 1.24; 95% CI: 1.02-1.51; online supplemental Table 1).

### Prenatal BTEX Exposure and Respiratory Infection

Overall BTEX quartiles were associated with respiratory infection in both unadjusted (p = 0.002) and adjusted models (p = 0.003), with the second quartile demonstrating the lowest risk of respiratory infection, and the first quartile demonstrating the highest risk of respiratory infection (Figure 1). In the adjusted model, pairwise comparisons showed that children in the second quartile of BTEX exposure had 0.58 (99% CI: 0.39-0.88) times lower risk of respiratory infection than those in the first exposure quartile (Figure 2). All other pairwise comparisons did not reach statistical significance at the ∼1% significance threshold (0.05/6) after Bonferroni correction in the adjusted model.

**Figure 1:**
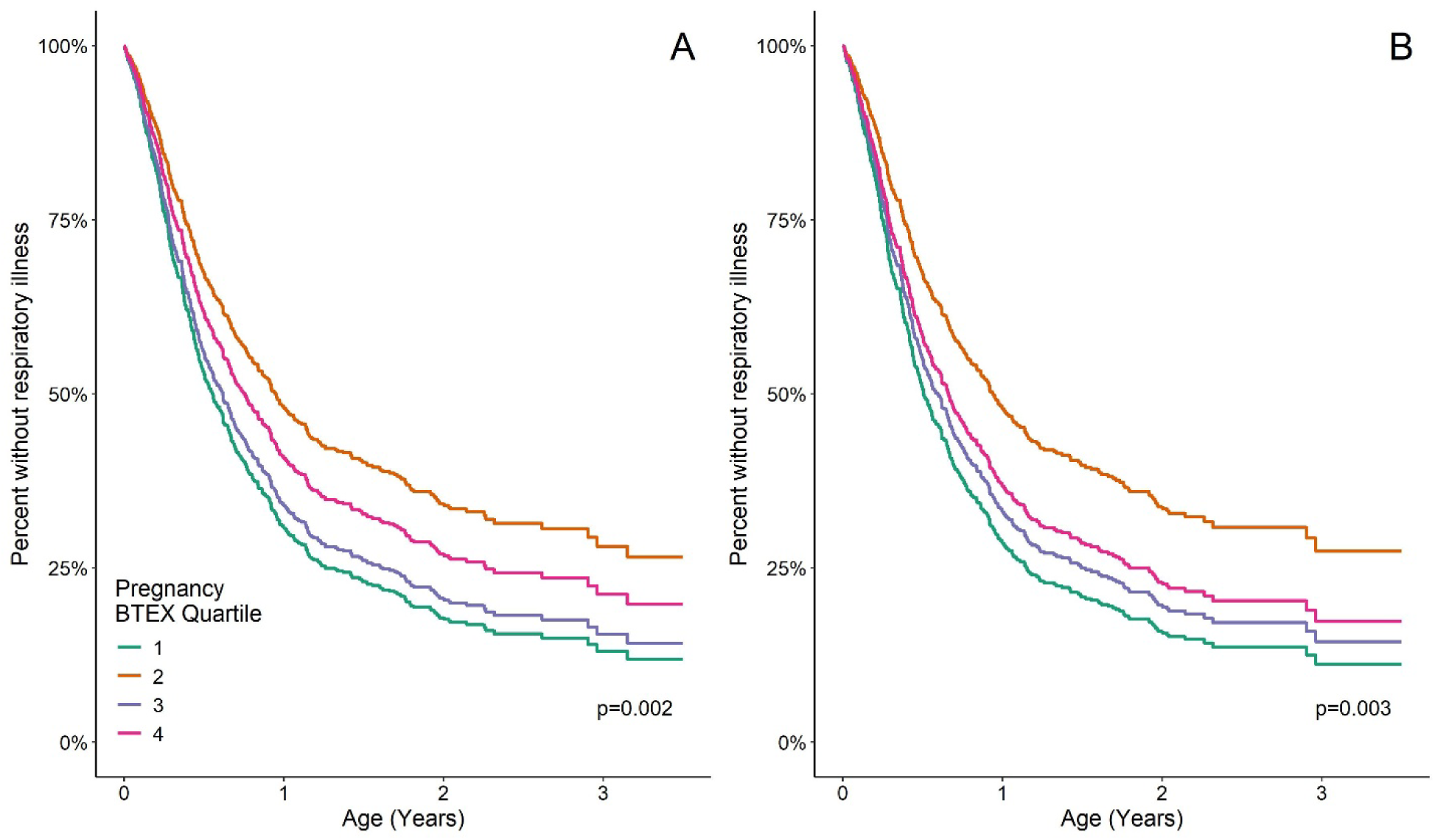
Survival curves showing risk of respiratory infection by quartile of BTEX during pregnancy in both unadjusted (A) and adjusted (B) model (adjusted for daycare attendance in first 6 months, first born status, season of birth, year of birth, and breastfeeding status at 1 month). Abbreviations: BTEX, benzene, toluene, ethylbenzene, and xylene.

**Figure 2:**
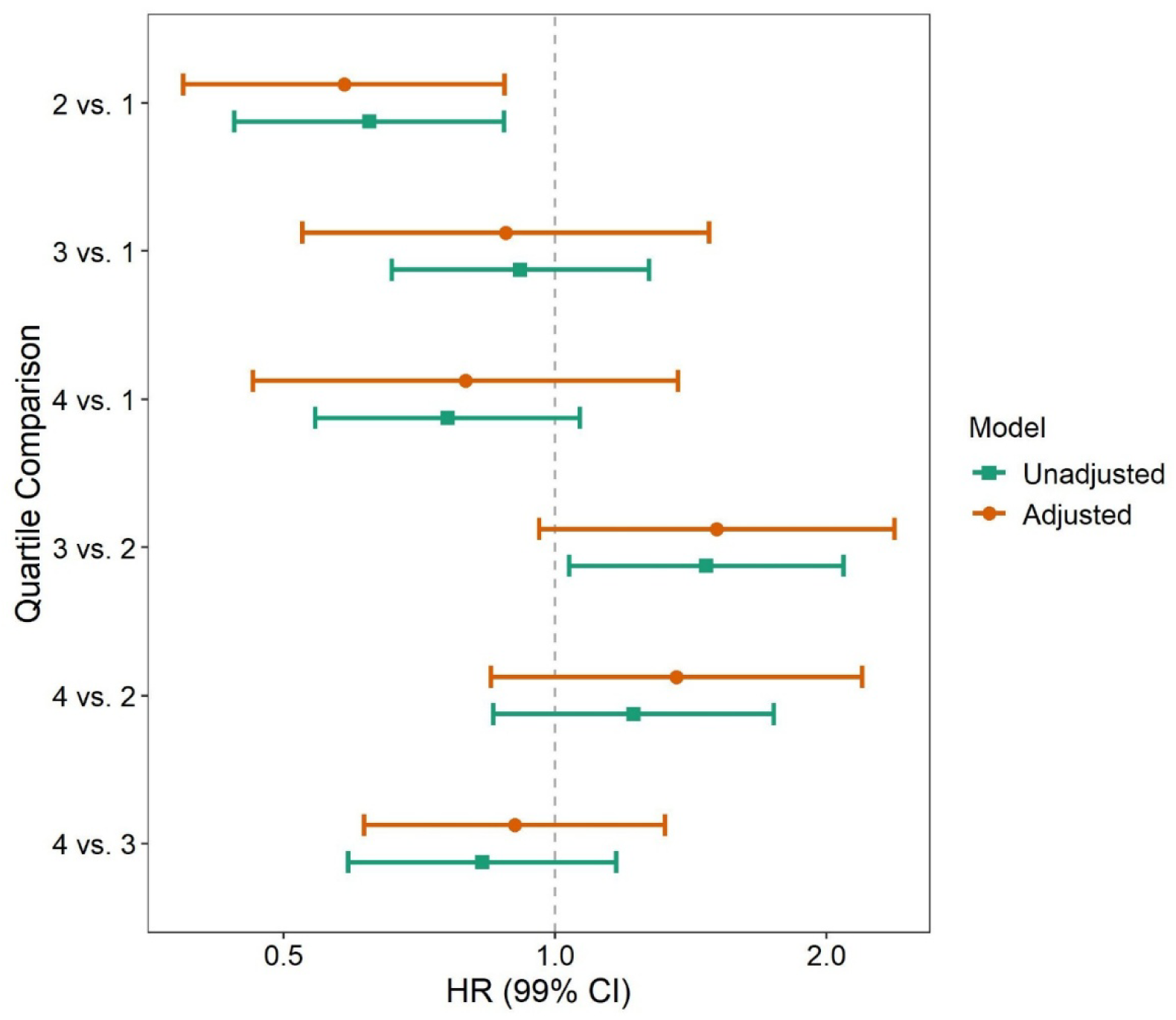
Pairwise comparison of risk of respiratory infection by quartile of BTEX during pregnancy in both unadjusted and adjusted model (adjusted for daycare attendance in first 6 months, first born child, season of birth, year of birth, and breastfeeding status at 1 month). To account for multiple testing correction using the Bonferroni method, 99% confidence intervals (CI) accompany hazard ratio (HR) estimates. Abbreviations: BTEX, benzene, toluene, ethylbenzene, and xylene.

Trimester-specific BTEX quartiles were not associated with risk of respiratory infection (online supplemental Figure 5). Further, no significant effect modification by daycare attendance, sex, or preterm birth was identified in the association between overall and trimester-specific BTEX and respiratory infection risk (online supplemental Table 2).

### BTEX Prenatal Exposure and URI/LRI

The median point at which 50% of the children had a URI (survival time) was 1.1 years, whereas approximately 72% had not reported any LRI through follow-up. No association was found between prenatal BTEX quartiles, after covariate adjustment, for either URI (p = 0.37) or LRI (p = 0. 12); online supplemental Figure 6). All adjusted pairwise comparisons were non-significant (online supplemental Figure 7). However, there was a significant interaction between prenatal BTEX quartile and child sex on the risk of URI (interaction p = 0.028; online supplemental Table 3). When stratified by sex, a significant association was found in males (p = 0.011), but not females (p = 0.81; Figure 3); specifically, males in the first quartile of prenatal BTEX exposure had the highest risk of URI compared with those in the second quartile.

**Figure 3:**
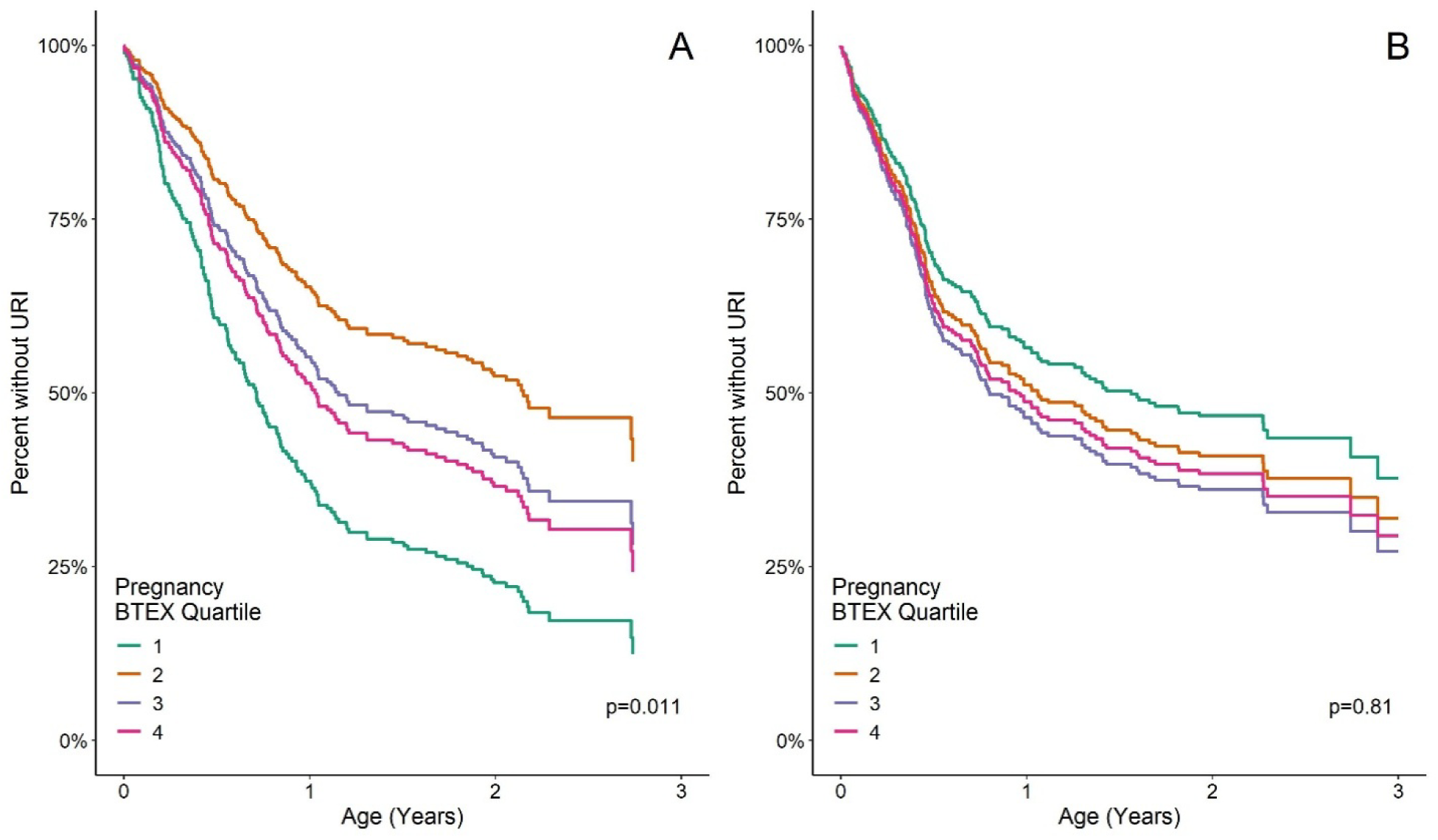
Survival curves showing risk of URI by quartile of BTEX during pregnancy, within males (A) and females (B) separately. Curves are adjusted for daycare attendance in the first 6 months, first born child, season of birth, year of birth, and breastfeeding status at 1 month. Overall p-values are shown. Abbreviations: BTEX, benzene, toluene, ethylbenzene, and xylene; URI, upper respiratory infection.

Trimester-specific BTEX quartiles were not associated with risk of URI or LRI (online supplemental Figure 8) and no significant effect modification was identified (online supplemental Table 3).

### Hospitalization for Respiratory infection

Sixty children were ever hospitalized for a respiratory infection during the first 2 years of life. No association was found between prenatal BTEX exposure or trimester-specific BTEX exposure and odds of being hospitalized for the respiratory infection (online supplemental Tables 4 and 5). Effect modification was not evaluated due to small sample sizes.

## DISCUSSION

We investigated the association between prenatal BTEX exposure and occurrence of respiratory infections during the first 2 years of life, finding a nonlinear association between prenatal BTEX exposure and risk of any respiratory infections. Results were not expected; children in the second quartile of BTEX exposure had lower risk of respiratory infection compared to those in the first quartile and those in the first quartile of exposure (lowest exposure) had the highest risk of respiratory infection. Further, when examining URI and LRI separately, a similar association was observed only in males for URI.

Nonlinear associations between air pollutants and health outcomes, including respiratory infections, have been reported in previous studies and are biologically plausible given the multifactorial nature of these outcomes.^15,30,53,54^ The effects of air pollutants such as BTEX may vary according to meteorological conditions, season, the physical and chemical properties of each pollutant, timing and duration of exposure, socioeconomic conditions, and individual susceptibility.^49,55,56^ Therefore, flexible modeling approaches, as used in this study, may better characterize exposure–response relationships.^57^

Few previous studies have investigated prenatal exposure to VOCs and respiratory infections in early childhood,^16,30^ therefore, limiting the opportunity to compare our findings to others. This is further complicated by the heterogeneity of the definition of both exposure (type of pollutants and methods used to assess outdoor or indoor levels) and outcomes (e. g. any respiratory infection, URIs or LRIs only).^16,58^ Our results were not consistent with Aguilera et al.^30^ who reported a 10% increase in relative risk for each 1 µg/m^3^ increase in benzene during the second trimester with caregiver-reported doctor-diagnosed LRI (up to 18 months of age). While our approach used pollutant-specific temporal measurements to scale spatially resolved BTEX concentration surfaces while retaining intraurban spatial variability, Aguilera et al.^30^ used the pollutant with the highest correlation with benzene for temporal adjustment to overcome high missing data. Use of correlated co-pollutants as temporal surrogates may alter the classification or ranking of individual benzene exposures when surrogate temporal patterns diverge from those of benzene, particularly across pregnancy windows. Such exposure measurement error could attenuate or, depending on its structure, inflate estimated benzene associations, whereas our pollutant-specific temporal scaling avoids this source of uncertainty.

In a recent systematic review of 8 studies investigating prenatal exposure to ambient air pollution (nitrogen dioxide, particulate matter, carbon monoxide, ozone, and sulfur dioxide) and the risk of LRIs in children below 2 years old, 5 reported inconclusive results without a clear or consistent direction.^16^ There is some evidence of potential associations between air pollutants, including VOCs, and increased risk of other respiratory outcomes during the first 2 to 3 years of life. For example, prenatal indoor benzene exposure was associated with decreased lung function in 6-10-week-olds in South Africa.^59^ These previous results are not in line with ours and the difference of underlying mechanisms may be a reason.

Child sex was identified as a potential effect modifier in our study, with a non-linear association with URI detected in males. This finding was consistent with the hypothesis of higher susceptibility of males (fetus or infant) to toxicants^39^ and higher vulnerability of their developing lung to disease at earlier stages of life,^37^ when compared to girls. Previous studies suggest asexually dimorphic influence on pulmonary immune system development as a potential mechanism through which VOCs might harm the respiratory system.^34,35^

In our study, one possible explanation for the apparent protective association observed with the second quartile (compared with the first quartile) and the highest risk associated with the lowest exposure might be that moderate levels of BTEX exposure may trigger specific immune responses mitigating respiratory infection. Previous research on prenatal exposure to other environmental components such as pet allergens, and microorganisms, including viruses and bacteria, has suggested that some exposures may promote immune maturation and later protection in offspring.^63^ Concepts such as the “hygiene hypothesis”^64^ and “inflammatory resilience”^65^ have been proposed to explain these observations. These concepts cannot be directly extended to air pollutants, such as BTEX, given their distinct characteristics.

Nevertheless, it is important to consider that environmental pollutants may have complex or context-specific effects on immune development.^33,61,62^ Overall, the biological interpretation of our findings remains uncertain, as we are unable to investigate such underlying immune mechanisms. Also, the observed protective association in the second quartile (maintained when compared to any BTEX exposure quartile) may be due to chance, residual confounding, exposure misclassification, or other unmeasured factors.

Evidence from a systematic review, based mostly on studies of nonpregnant occupational populations, suggests that benzene exposure may disrupt immune regulation, with reported alterations in innate immune responses, natural killer cell activity, and immunoglobulin production, including immunoglobulin G and M and B- and T-cell activation.^60^ A study of ambient BTEX exposure among pregnant women showed associations with mid-pregnancy inflammatory biomarkers,^31^ while maternal benzene exposure during pregnancy was associated with altered T-cell lymphocyte profiles in newborn cord blood.^33^ However, to our knowledge, no study conducted in humans has specifically investigated the immune mechanisms linking prenatal BTEX exposure to early-life respiratory infections. Recently Maxwell et al.,^35^ reported in a mouse study that prenatal exposure to benzene may interact with fetal sex to durably reprogram respiratory immunity. In that study, prenatal benzene exposure resulted in sex-specific immune dysregulation, with females showing exaggerated antiviral and inflammatory responses following viral infection, whereas males displayed increased susceptibility to lipopolysaccharide-induced inflammation.^35^ In non-pregnant humans, studies showed that air pollutants may act like an adjuvant by intensifying specific immune responses to some antigens like allergens and viruses.^33^ Indeed, in vitro diesel exhaust particles induce immunoglobulin E production and increased T lymphocytes.^33,61,62^

Our study has several strengths. First, this work contributes to the limited body of literature examining the impact of prenatal VOC exposure on respiratory infections in urban US settings, where compounds such as BTEX are commonly present,^21,66,67^ yet difficult to model.^68^ In contrary to criteria pollutants (nitric dioxide, particle matter, and sulfur dioxide) with publicly available data in US urban areas^68^ like Detroit,^66^ monitoring and modelling of VOCs exposure is challenging as data is limited and the minimum requirement for geospatial modelling is not satisfied.^69^ However, this work benefited from previous projects at the local level (through the Geospatial Determinants of Health Outcomes Consortium)^44^ with integrated state and federal level data,^41–43^ which allowed estimating monthly ambient BTEX exposure surfaces across a 5-year period in a spatially heterogeneous urban airshed. Indeed, the ambient air dataset provided strong temporal coverage during the period of interest, with temporally resolved monitoring conducted at 68 locations across Detroit using 2 independent datasets. This represents an important strength relative to reliance on a single central-site monitor, because temporal trends were informed by multiple spatially distributed locations.^70,71^ Second, this is a longitudinal dataset with frequent parental questionnaires and we employed a time-to-event analytical framework, allowing us to account for the temporal dimension of respiratory infection occurrence during early childhood. As the outcome was interval-censored (i.e., the exact timing of infection was unknown but occurred between 2 assessment points), we applied a random point imputation approach to assign event times. This method has been shown to produce less biased and more accurate incidence estimates compared to the commonly used midpoint imputation approach.^45^ Finally, unlike previous work,^16^ we explored the potential subgroup-specific effects of preterm birth, daycare attendance, and sex on the association between prenatal BTEX exposure and respiratory infections, thereby providing additional insight into possible underlying mechanisms.

However, our study has several limitations. A key limitation is the potential misclassification of prenatal BTEX exposure, assessed using a geospatial model that captures broad spatial and temporal variability but does not fully reflect individual-level exposure. Also, geospatially modeled air pollutants do not account for personal factors such as time-activity patterns and indoor sources, may not fully capture short-term shifts in local source activity, housing characteristics, traffic patterns, meteorology, or neighborhood-scale variability that occurred between sampling periods.^72,73^ For example, in Detroit, vapor intrusion has been identified as a potential pathway of VOC exposure, which would not be captured by ambient models.^20^ Assessing indoor BTEX concentrations, using wearable technology (such as silicone bracelets), or using biomarkers of BTEX metabolites may provide a more accurate estimate of individual exposure, especially given that nearly one-third of participants in our study reported exposure to secondhand smoke.^74^ We were also not able to account for maternal residential mobility during the pregnancy, which may also have led to potential misclassification.^75^ Additionally, due to the spatial coverage of the BTEX model, our analyses were effectively restricted to mothers residing in Detroit or near city boundaries. As a result, our findings may not be generalizable to the entire cohort and those living in suburban locations. Another important consideration is that we did not account for postnatal exposures, though these may strongly correlate with prenatal exposure,^16^ incorporating postnatal exposure assessment in future analyses may help clarify windows of susceptibility. Finally, respiratory outcomes were based on parent or caregiver reports, which are subject to measurement error due to variability in caregiver interpretation, potential recall bias, and the lack of clinical validation. These limitations may lead to both over- and underestimation of true respiratory infection occurrence.

## Conclusion

Our study aimed to address a gap in literature regarding the impact of prenatal VOC exposure, specifically BTEX, on the risk of respiratory infections in early life. Our findings suggest an inverse non-linear relationship between prenatal BTEX exposure and respiratory infection risk in offspring; the second quartile being associated with lower risk and the lowest quartile with highest risk. Potential evidence of a sex specific effect in males having a similar non-linear association with URI was also detected. Despite the use of data collected between 2003-2007 for this study, the results are still relevant as BTEX exposure remains a public health issue in urban context where most of the US population lives. However, further studies are needed to examine the complex exposure–response relationship along with mechanistic studies to guide the elaboration of adequate policies to protect children’s health.

## Data Availability

Data are available on reasonable request. Please direct any inquiries to the WHEALS Research Manager, Kyra Jones, at (313) 874-7390.

