## Supplemental document for "Prenatal Exposure to Benzene, Toluene, Ethylbenzene, and Xylene and Respiratory Infections During the First Two Years of Life: Findings from a US Birth Cohort"

### Supplemental Material

#### Figures

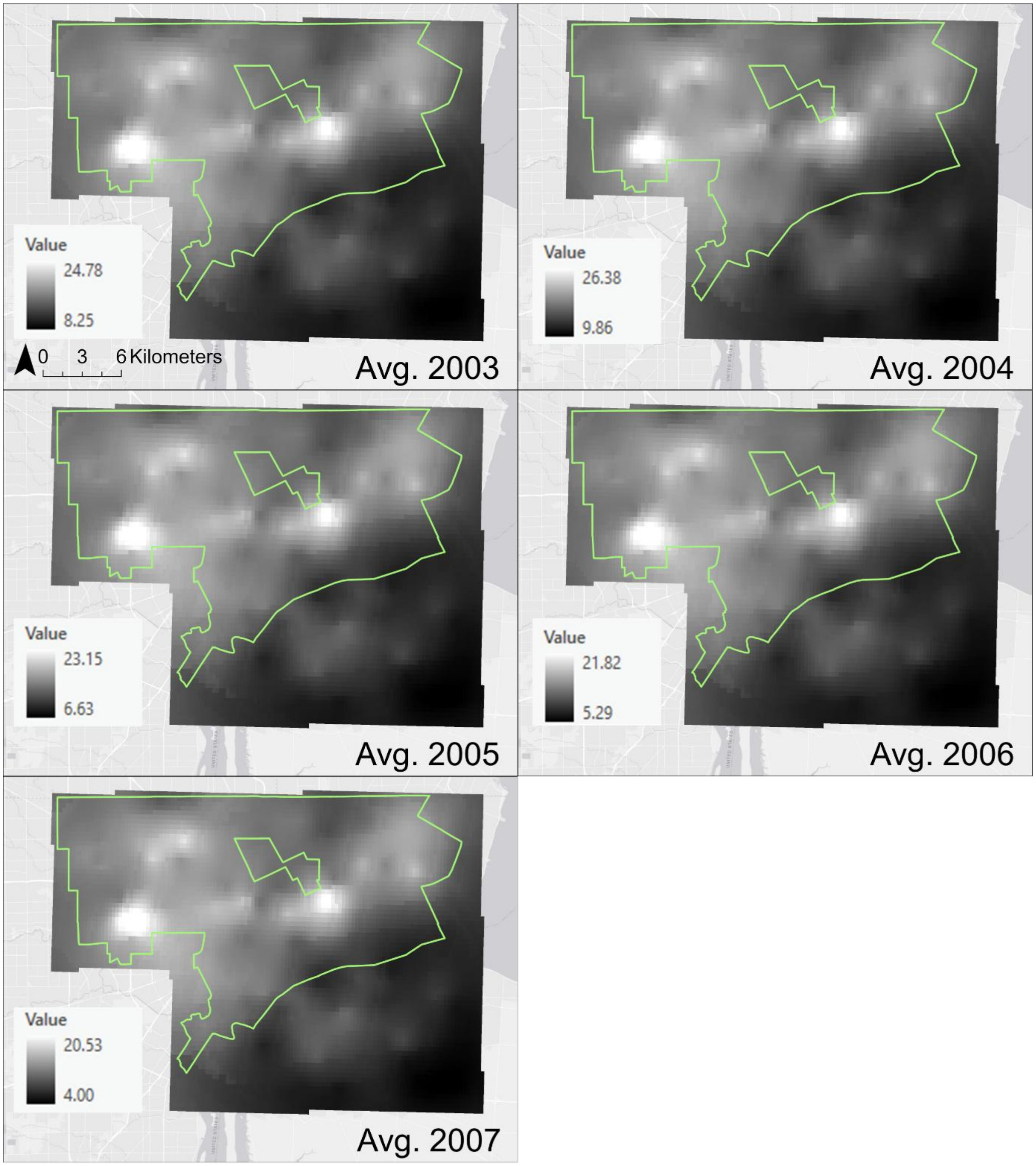


**Online supplemental Figure 1:** Geospatial models of annual average BTEX concentrations from 2003 to 2007, reported in micrograms per cubic meter. Each yearly surface represents the average concentration across the study area derived from monthly concentration models with a 300 × 300 m grid spacing. The green line represents the boundaries of Detroit. Abbreviations: Avg. Average; BTEX. benzene, toluene, ethylbenzene, and xylene.

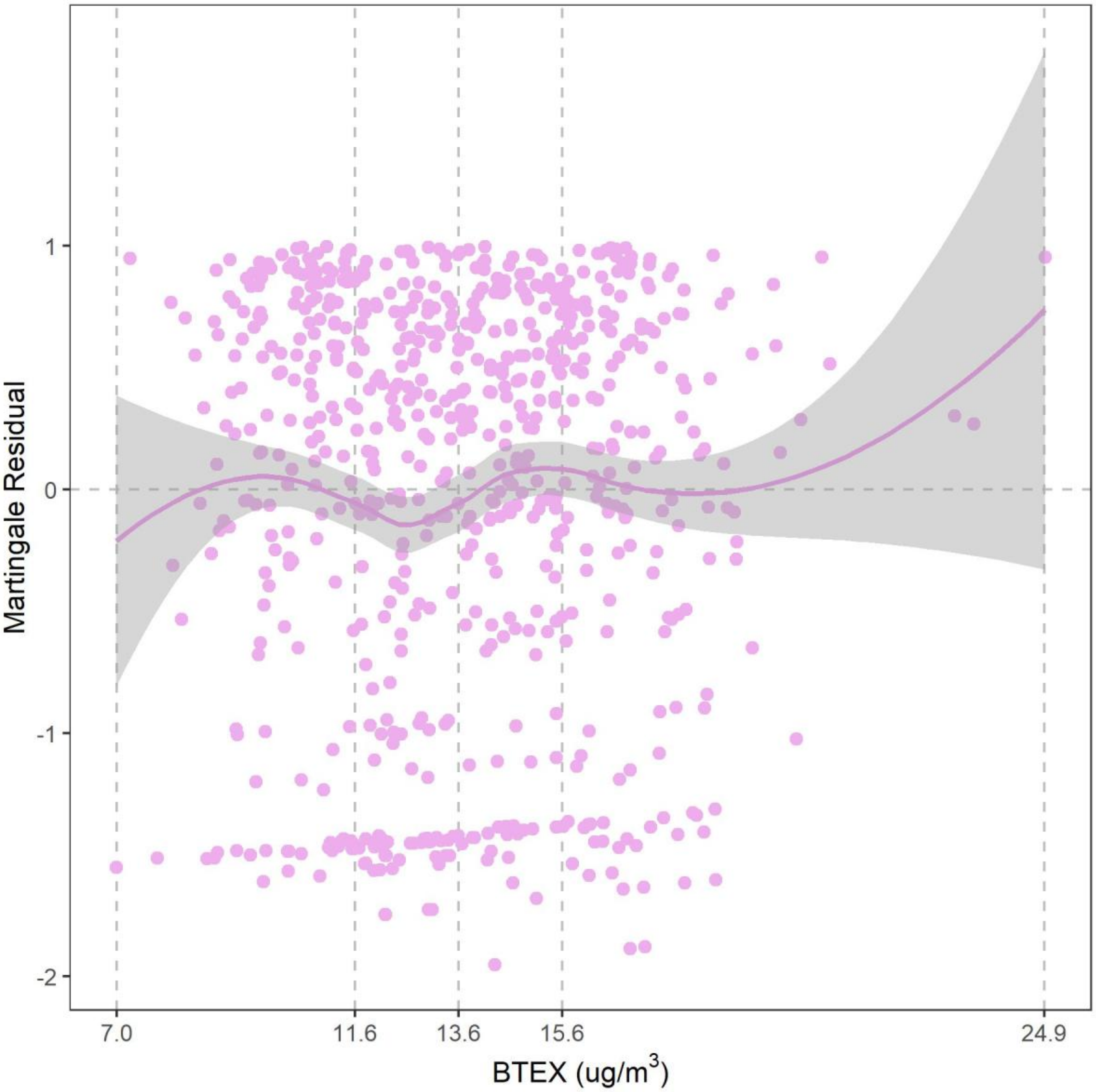


**Online supplemental Figure 2:** Examination of the linearity assumption by plotting martingale residuals (y-axis) from the unadjusted cox model versus continuous BTEX (x-axis). Quartile cut points are shown using vertical lines. Abbreviations: BTEX. benzene, toluene, ethylbenzene, and xylene.

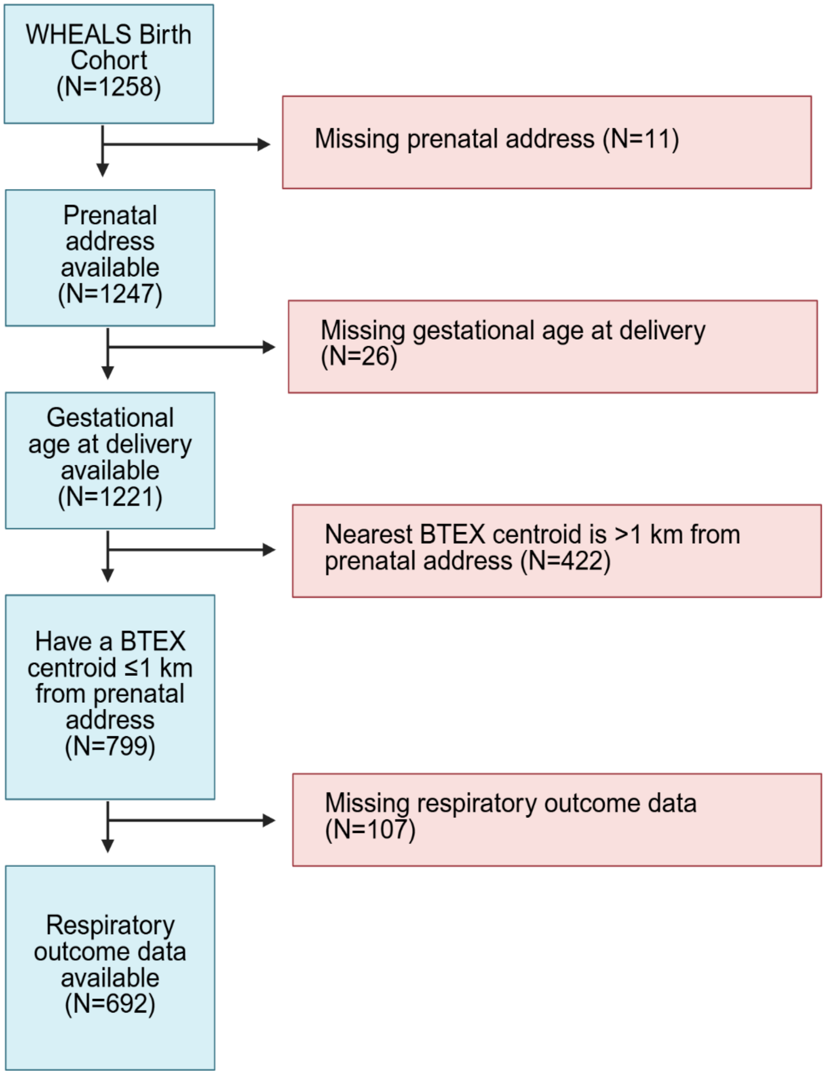


**Online supplemental Figure 3:** Flow diagram demonstrating creation of final analytic dataset

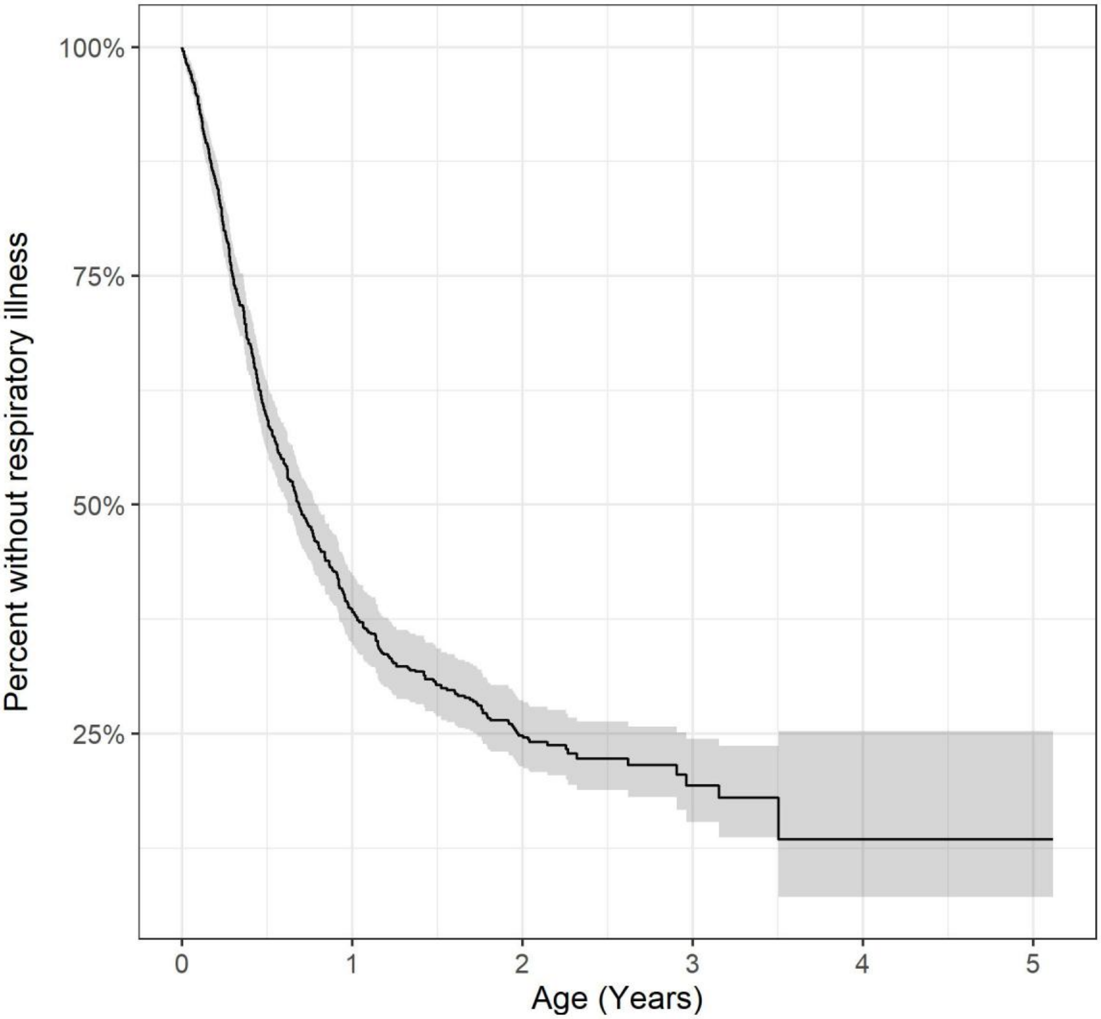


| | | | | | | |
|---|---|---|---|---|---|---|
| At Risk | 692 | 215 | 118 | 16 | 2 | 1 |
| Events | 0 | 396 | 465 | 475 | 477 | 477 |

**Online supplemental Figure 4:** Survival plot for risk of respiratory illness throughout follow-up among those included in analyses (N = 692).

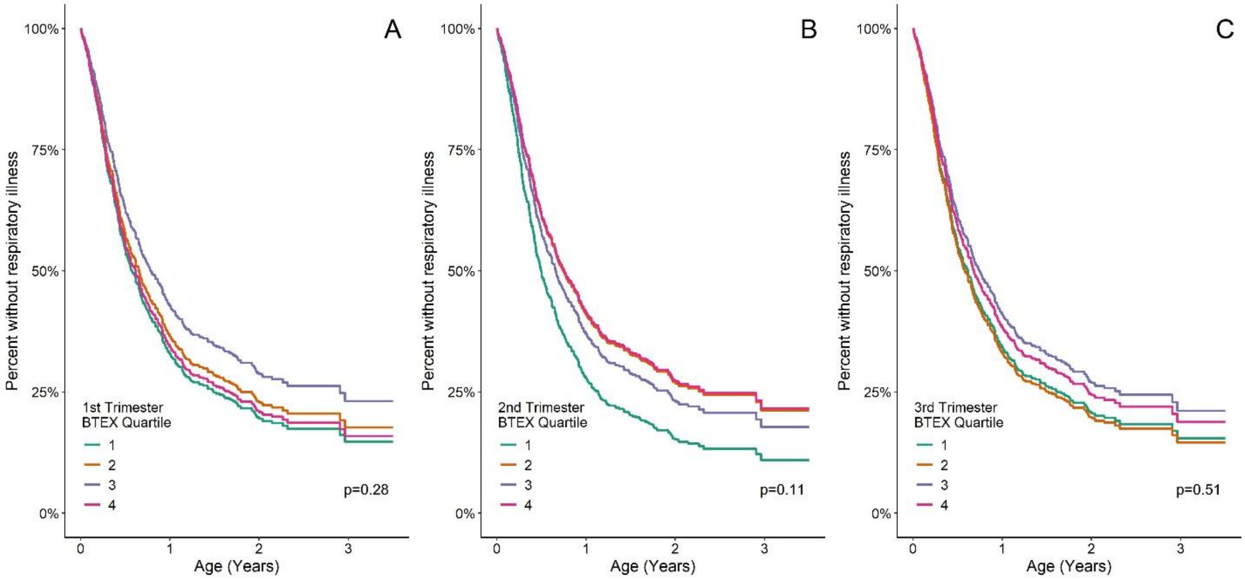


**Online supplemental Figure 5:** Survival curves showing risk of respiratory illness by quartile of BTEX at each trimester (A: First Trimester, B: Second Trimester; and C: Third Trimester). Curves are from the adjusted model (adjusted for daycare attendance in first 6 months, first born child, trimester season, year of birth, and breastfeeding status at 1 month). Overall p-values are shown. Abbreviations: BTEX. benzene, toluene, ethylbenzene, and xylene.

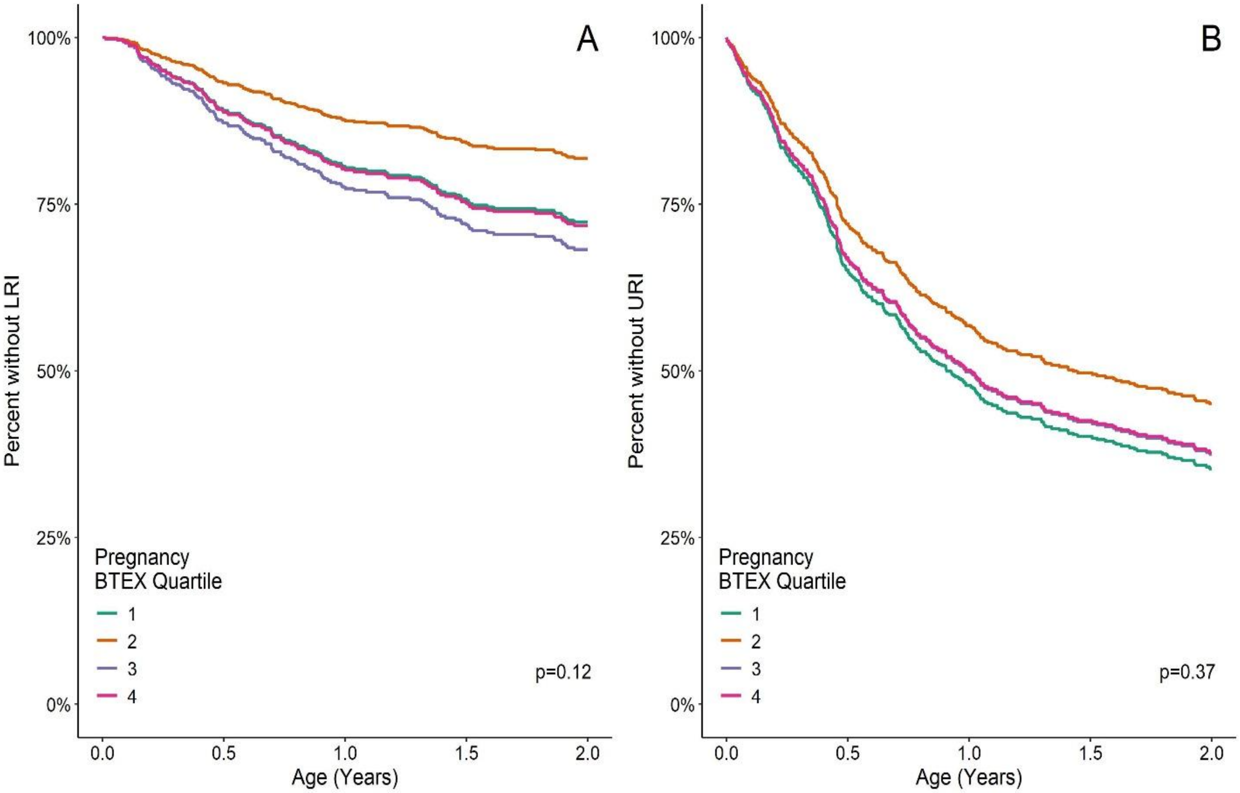


**Online supplemental Figure 6:** Survival curves showing risk of LRI (A) and URI (B) by quartile of BTEX during pregnancy, after adjusting for daycare attendance in first 6 months, first born child, season of birth, year of birth, and breastfeeding status at 1 month. Overall p-values are shown. Abbreviations: BTEX, benzene, toluene, ethylbenzene, and xylene; LRI, lower respiratory infection; URI, upper respiratory infection.

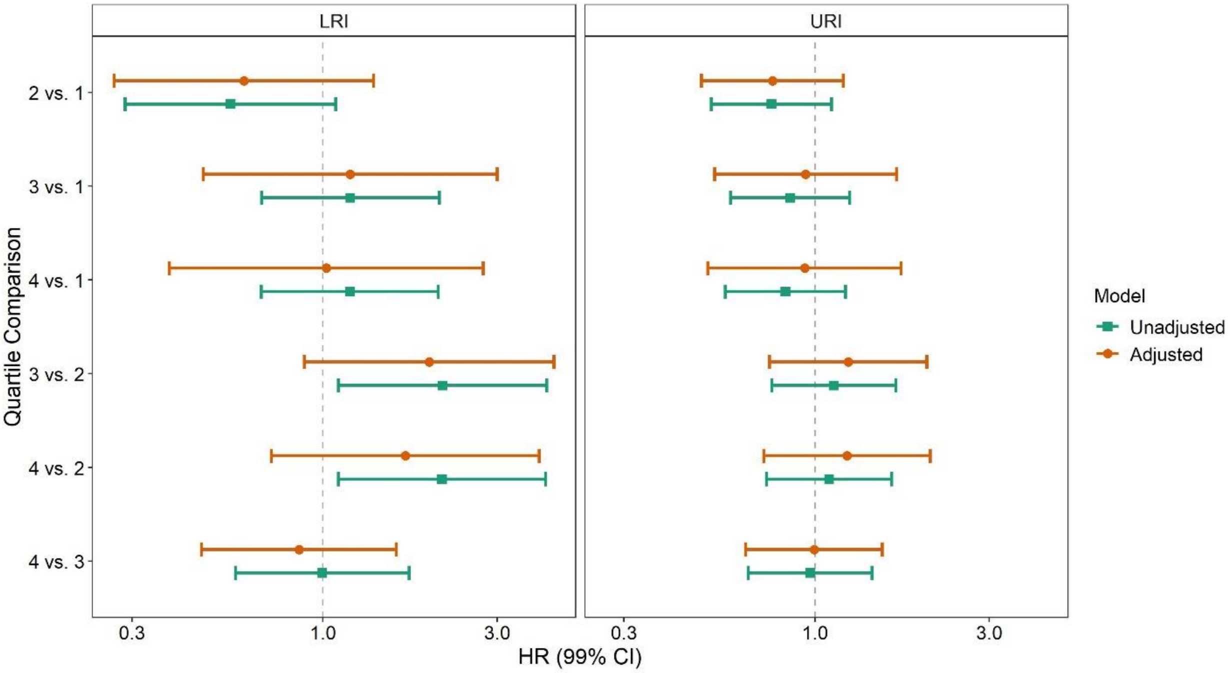


**Online supplemental Figure 7:** Risk of LRI and URI by quartile of BTEX during pregnancy in both unadjusted and adjusted model (adjusted for daycare attendance in first 6 months, first born child, season of birth, year of birth, and breastfeeding status at 1 month). All pairwise comparisons are shown; therefore, 99% CIs accompany HR estimates to account for multiple testing correction using Bonferroni. Abbreviations: BTEX, benzene, toluene, ethylbenzene, and xylene; HR, hazard ratio. LRI, lower respiratory infection; URI, upper respiratory infection.

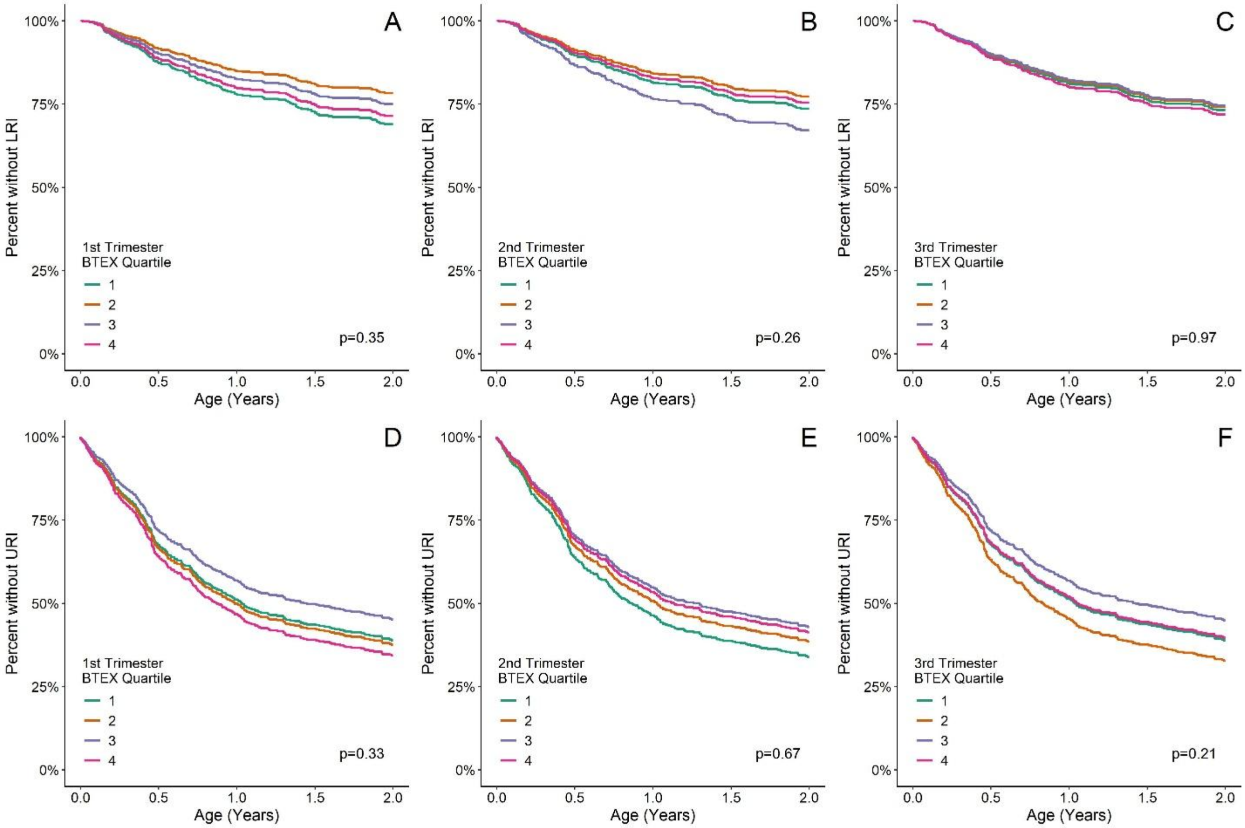


**Online supplemental Figure 8:** Survival curves showing risk of LRI (A-C) and URI (D-F) by quartile of BTEX at each trimester (A+D: $1^{st}$ Trimester, B+E: $2^{nd}$ Trimester; C+F: $3^{rd}$ Trimester). Curves are from the adjusted model (adjusted for daycare attendance in first 6 months, first born child, trimester season, year of birth, and breastfeeding status at 1 month). Overall p-values are shown. Abbreviations: BTEX, benzene, toluene, ethylbenzene, and xylene; HR, hazard ratio. LRI, lower respiratory infection; URI, upper respiratory infection.

### Tables

**Online supplemental Table 1: Association between covariates and risk of respiratory illness.**

| Variable | Comparison | p-value[a] | HR (95% CI) | p-value[b] |
|---|---|---|---|---|
| Maternal education | Some college vs. ≤ high school | 0.35 | 1.17 (0.94-1.46) | 0.15 |
| | ≥ Bachelor's degree vs. ≤ high school | | 1.10 (0.84-1.43) | 0.49 |
| Prenatal household smoking | Yes vs. no | 0.35 | 0.91 (0.74-1.11) | 0.35 |
| Maternal body mass index | Per 1 $kg/m^2$ increase | 0.38 | 0.99 (0.98-1.01) | 0.38 |
| First born child | Yes vs. no | 0.55 | 0.94 (0.78-1.14) | 0.55 |
| Gestational age at birth | Per 1 week increase | 0.30 | 0.97 (0.92-1.02) | 0.30 |
| Child race | Black vs. White | 0.12 | 1.00 (0.71-1.39) | 0.98 |
| | Other/Multiracial vs. White | | 1.28 (0.88-1.87) | 0.20 |
| Child sex | Female vs. male | 0.30 | 0.91 (0.76-1.09) | 0.30 |
| Daycare attendance in first 6 months | Yes vs. no | 0.030 | 1.24 (1.02-1.51) | **0.030*** |
| Season of delivery | Spring vs. winter | 0.17 | 1.03 (0.78-1.37) | 0.83 |
| | Summer vs. winter | | 1.27 (0.97-1.66) | 0.080 |
| | Fall vs. winter | | 1.01 (0.77-1.32) | 0.95 |
| Year of delivery | 2005 vs. 2003-2004 | 0.87 | 1.01 (0.79-1.29) | 0.93 |
| | 2006 vs. 2003-2004 | | 0.98 (0.77-1.25) | 0.86 |
| | 2007 vs. 2003-2004 | | 1.09 (0.84-1.42) | 0.50 |
| Breastfeeding status at 1 month | Mixed feeding vs. formula fed | 0.83 | 1.01 (0.81-1.26) | 0.91 |
| | Breastfed vs. formula fed | | 0.92 (0.65-1.31) | 0.64 |

HR, hazard ratio

* Bold text indicates a statistically significant interaction (p-value$<0.05$).

[a] Overall p-value for the variable.

[b] p-value for each category compared with the reference category.

**Online supplemental Table 2: Effect modification in the relationship between overall and trimester-specific BTEX during pregnancy and respiratory infection.**

| Exposure | Effect Modifier | Trimester | Interaction p-value[a] |
| --- | --- | --- | --- |
| Quartiles of BTEX during pregnancy | Daycare attendance in first 6 months | - | 0.90 |
| | Sex | - | 0.22 |
| | Preterm birth | - | 0.80 |
| Quartiles of BTEX during pregnancy | Daycare attendance in first 6 months | First | 0.78 |
| | | Second | 0.40 |
| | | Third | 0.12 |
| | Sex | First | 0.73 |
| | | Second | 0.59 |
| | | Third | 0.24 |
| | Preterm birth | First | 0.62 |
| | | Second | 0.83 |
| | | Third | 0.37 |

BTEX, benzene, toluene, ethylbenzene, and xylene.

[a]Interaction term from a Cox regression model after adjusting for daycare attendance in first 6 months, first born child, season of birth (trimester season for models considering trimester-specific exposure), year of birth, and breastfeeding status at 1 month.

**Online supplemental Table 3: Effect modification in overall and trimester-specific BTEX during pregnancy for URI and LRI outcomes.**

| Outcome | Exposure | Effect Modifier | Trimester | Interaction p-value[a] |
| --- | --- | --- | --- | --- |
| LRI | Quartile of BTEX during pregnancy | Daycare attendance in first 6 months | - | 0.48 |
| | | Sex | - | 0.95 |
| | | Preterm birth | - | 0.54 |
| URI | Quartile of BTEX during pregnancy | Daycare attendance in first 6 months | - | 0.74 |
| | | Sex | - | **0.028*** |
| | | Preterm birth | - | 0.41 |
| LRI | Quartile BTEX | Daycare attendance in first 6 months | First | 0.19 |
| | | | Second | 0.56 |
| | | | Third | 0.074 |
| | | Sex | First | 0.70 |
| | | | Second | 0.47 |
| | | | Third | 0.67 |
| | | Preterm birth | First | 0.43 |
| | | | Second | 0.82 |
| | | | Third | 0.26 |
| URI | Quartile BTEX | Daycare attendance in first 6 months | First | 0.36 |
| | | | Second | 0.96 |
| | | | Third | 0.060 |
| | | Sex | First | 0.20 |
| | | | Second | 0.11 |
| | | | Third | 0.096 |
| | | Preterm birth | First | 0.31 |
| | | | Second | 0.41 |
| | | | Third | 0.16 |

BTEX, benzene, toluene, ethylbenzene, and xylene; LRI, lower respiratory infection; URI, upper respiratory infection.

[a]Interaction term from a Cox regression model after adjusting for daycare attendance in first 6 months, first born child, season of birth (trimester season for models considering trimester-specific exposure), year of birth, and breastfeeding status at 1 month.

*Bold text indicates a statistically significant interaction ($P<0.05$)

**Online supplemental Table 4: Association between BTEX during pregnancy and odds of ever being hospitalized for respiratory illness.**

| Predictor | Comparison | Model | OR (95% CI)[a] | p-value |
| --- | --- | --- | --- | --- |
| Quartile of BTEX | 2 vs. 1 | Unadjusted[b] | 0.91 (0.42-1.96) | 0.82 |
| | 3 vs. 1 | | 1.81 (0.87-3.81) | 0.11 |
| | 4 vs. 1 | | 0.90 (0.39-2.00) | 0.79 |
| | 2 vs. 1 | Adjusted[c] | 0.96 (0.37-2.43) | 0.93 |
| | 3 vs. 1 | | 1.65 (0.51-5.23) | 0.40 |
| | 4 vs. 1 | | 0.51 (0.12-1.99) | 0.33 |

BTEX, benzene, toluene, ethylbenzene, and xylene.

[a]Interpreted as the change in odds of ever being hospitalized for respiratory illness for specified comparison.

[b]Model N=384.

[c]Model N=374; adjusted for daycare attendance in first 6 months, first born child, season of birth, year of birth, and breastfeeding status at 1 month.

**Online supplemental Table 5: Association between trimester-specific BTEX and odds of ever being hospitalized for respiratory illness.**

| Predictor | Comparison | BTEX Trimester | Model | OR (95% CI)[a] | p-value |
|---|---|---|---|---|---|
| Quartile of BTEX | 2 vs. 1 | First | Unadjusted[b] | 0.90 (0.42-1.86) | 0.77 |
| | 3 vs. 1 | | | 0.89 (0.39-1.95) | 0.77 |
| | 4 vs. 1 | | | 1.17 (0.55-2.46) | 0.67 |
| | 2 vs. 1 | | Adjusted[c] | 0.82 (0.34-1.94) | 0.65 |
| | 3 vs. 1 | | | 0.58 (0.19-1.70) | 0.33 |
| | 4 vs. 1 | | | 0.48 (0.14-1.63) | 0.24 |
| | 2 vs. 1 | Second | Unadjusted[b] | 1.37 (0.63-3.06) | 0.43 |
| | 3 vs. 1 | | | 1.92 (0.89-4.25) | 0.10 |
| | 4 vs. 1 | | | 1.39 (0.60-3.20) | 0.44 |
| | 2 vs. 1 | | Adjusted[c] | 1.50 (0.56-4.11) | 0.42 |
| | 3 vs. 1 | | | 2.12 (0.67-6.86) | 0.20 |
| | 4 vs. 1 | | | 1.03 (0.23-4.47) | 0.97 |
| | 2 vs. 1 | Third | Unadjusted[b] | 1.00 (0.44-2.22) | 0.99 |
| | 3 vs. 1 | | | 1.66 (0.79-3.52) | 0.18 |
| | 4 vs. 1 | | | 1.29 (0.57-2.88) | 0.54 |
| | 2 vs. 1 | | Adjusted[c] | 0.93 (0.35-2.48) | 0.89 |
| | 3 vs. 1 | | | 1.94 (0.68-5.66) | 0.22 |
| | 4 vs. 1 | | | 0.78 (0.18-3.31) | 0.74 |

[a]Interpreted as the change in odds of ever being hospitalized for respiratory illness for specified comparison.

[b]Model N=384.

[c]Model N=374; adjusted for daycare attendance in first 6 months, first born child, trimester season, year of birth, and breastfeeding status at 1 month.
